# Atherosclerotic Stroke Etiology and Cerebrovascular, Clinical, and Procedural Phenotypes in Patients Selected for Endovascular Therapy

**DOI:** 10.64898/2026.12.22.26371309

**Authors:** Jing Wang, Aditi Deshpande, Seajin Yi, Anthony J. Doane, Zelalem Bahiru, Laith R. Altaweel, Andrew Gong, James D. McEachern, Kaveh Laksari, Pouya Tahsili-Fahadan

## Abstract

**Background:** Atherosclerotic stroke may differ from stroke of other etiologies in initial severity, vascular morphology, procedural complexity and recovery. We evaluated these associations in patients selected for endovascular therapy (EVT).

**Methods:** In this retrospective cohort study, we analyzed 723 patients in a single-center EVT-intended registry extract with recorded etiologic classifications. Extracranial large-artery atherosclerosis and intracranial atherosclerotic disease (ICAD) constituted atherosclerotic large-vessel disease (LVD). Six computed tomography angiography (CTA)-derived vascular measures, clinical, perfusion and procedural variables and outcomes were compared using regression with robust standard errors, with subtype and successful-reperfusion analyses. Missing 90-day outcomes were evaluated using inverse-probability weighting and pattern-mixture sensitivity analyses.

**Results:** Among 723 patients, 102 had LVD (57 extracranial; 45 ICAD). LVD was associated with lower presenting National Institutes of Health Stroke Scale (NIHSS) scores (adjusted mean difference −4.37, 95% CI −5.83 to −2.91) but higher baseline-adjusted NIHSS at 72 hours (+1.66, 0.09–3.23) and discharge (+2.01, 0.26–3.77). No CTA-derived vascular measure was statistically significant after false discovery rate (FDR) correction. ICAD was associated with longer recorded procedural duration versus cardioembolism (+12.35 minutes, 2.00–22.70), without a statistically supported difference in retrieval-pass counts. Baseline-adjusted NIHSS differences were smaller in successfully reperfused cases. Only presenting NIHSS associations remained statistically significant in a post hoc clinical FDR analysis. Among 553 of 554 patients with known 90-day outcomes and complete model covariates, the adjusted odds ratio for modified Rankin Scale (mRS) 0–2 comparing LVD with non-LVD was 0.84 (0.49– 1.42).

**Conclusions:** Atherosclerotic stroke was associated with milder presenting deficits without a demonstrated sustained functional advantage. Exploratory associations of ICAD with procedural duration and follow-up NIHSS conditional on presenting severity warrant further investigation.

## Introduction

The same angiographic arterial occlusion can arise through biologically distinct mechanisms. An embolus may acutely obstruct an otherwise patent vessel, whereas extracranial large-artery atherosclerosis and ICAD develop over a prolonged period before the index stroke. In patients with chronic flow-limiting disease, altered pressure gradients and collateral recruitment could influence the neurological burden at presentation. Whether these mechanisms produce measurable vascular-network changes on acute CTA is uncertain. A prior two-center study reported lower presenting NIHSS in ICAD-related large-vessel occlusion without significantly better discharge or 90-day outcomes [1].

ICAD may also create technical demands different from embolic occlusion. Residual stenosis, repeated evaluation of patency, reocclusion, angioplasty, stenting and antiplatelet decisions may prolong treatment independently of the number of retrieval passes. Contemporary systematic reviews describe heterogeneous reperfusion and functional outcomes and emphasize the uncertainty surrounding rescue-treatment comparisons [2–4]. Extracranial atherosclerosis may differ from ICAD in both vascular adaptation and procedural management, supporting separate evaluation of these etiologies.

Automated computed tomography angiography (CTA) analysis provides a complementary assessment of the cerebrovascular network. Previously described automated methods quantify arterial length, branching, caliber, tortuosity and fractal dimension and estimate a quantitative collateral index (qCI) based on hemispheric vascular filling [5–9]. Collateral recruitment is dynamic and territory-specific; measures derived from an acute contrast-opacified network cannot be equated with functional reserve [10,11]. To extend prior clinical comparisons with quantitative vascular and procedural phenotyping, we examined (1) global CTA morphology and qCI by stroke etiology; (2) presenting neurological and perfusion characteristics; and (3) procedural and neurological outcomes, including whether etiology-associated differences in follow-up NIHSS persisted among patients with successful reperfusion. These were related questions, not steps in an established causal pathway.

## Methods

### Study design and eligibility

This retrospective cohort study used a prospectively maintained EVT-intended registry at a single comprehensive stroke center, with catheter angiography undertaken with intent to perform EVT. The available adjudicated analytic extract comprised 723 records from January 2019 through April 2024, including 15 with documented interval recanalization before EVT. All 723 records were analyzed; the pre-extract screened denominator and exclusions were unavailable, so consecutiveness cannot be verified. The source working file contained 723 distinct patient identifiers; no repeat patient identifiers were identified. The analytic cohort, rather than a full screening flow, is shown in Figure 1.

**Figure 1.**
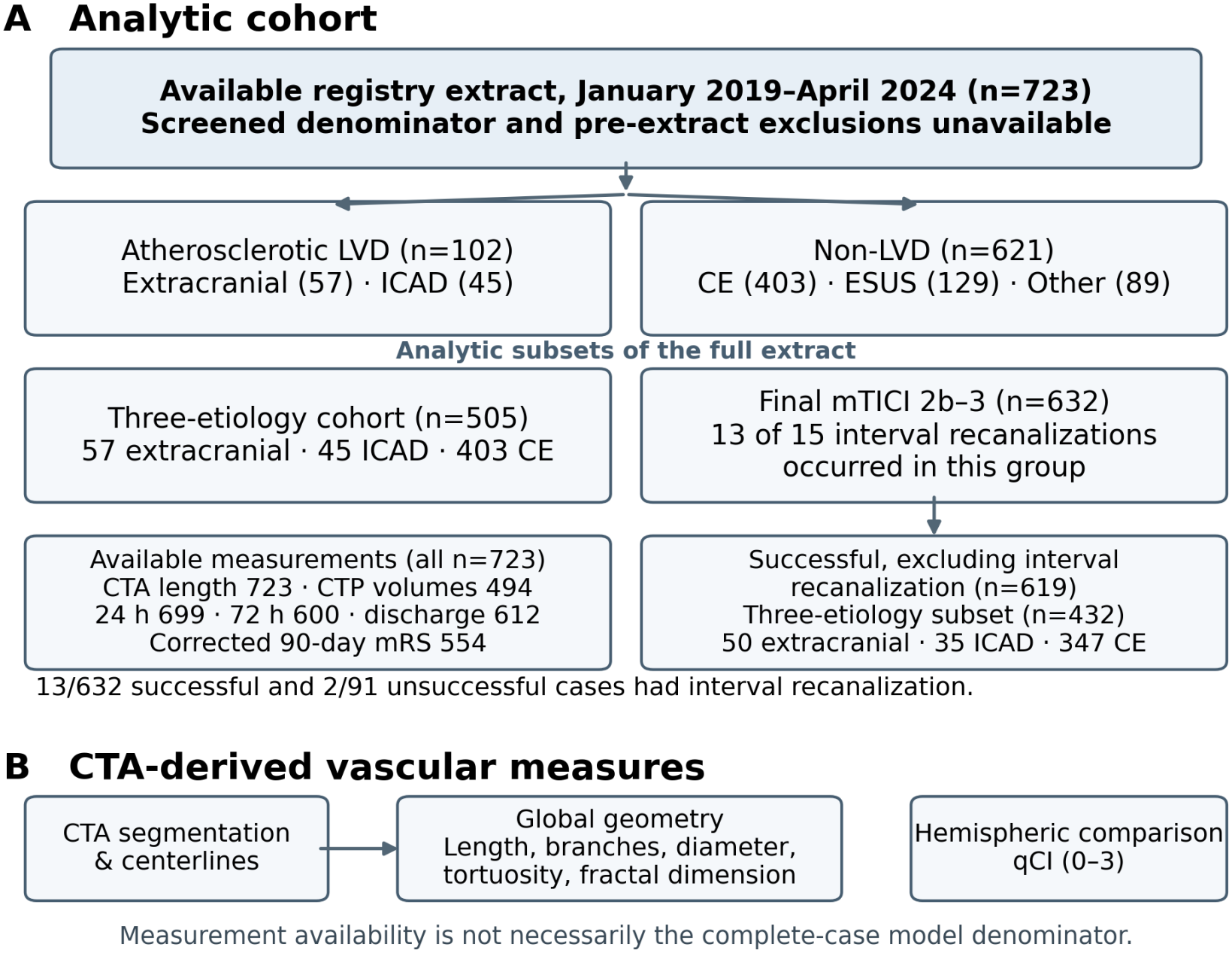
Analytic cohort and CTA measurement framework. (A) Composition of the available EVT-intended extract, three-etiology cohort, examination availability and corrected 90-day outcome ascertainment. The pre-extract screening denominator and exclusions were unavailable. Thirteen of 15 interval-recanalization cases had final mTICI 2b–3 and two had mTICI 0–2a. Excluding interval recanalization does not independently establish device deployment. (B) CTA segmentation and the separate global geometric and hemispheric filling measures. Abbreviations: CTA, computed tomography angiography; CTP, computed tomography perfusion; EVT, endovascular therapy; ESUS, embolic stroke of undetermined source; ICAD, intracranial atherosclerotic disease; LVD, atherosclerotic large-vessel disease; mRS, modified Rankin Scale; mTICI, modified Thrombolysis in Cerebral Infarction; NIHSS, National Institutes of Health Stroke Scale; qCI, quantitative collateral index; CE, cardioembolism.

The exposure was the recorded stroke mechanism, not simply the presence of atherosclerosis. Etiologies were extracranial large-artery atherosclerosis, ICAD, cardioembolism, cryptogenic/embolic stroke of undetermined source, or other determined cause. Atherosclerotic LVD comprised the first two groups to evaluate a shared atherosclerotic phenotype; the remaining etiologies formed the primary reference group. Because extracranial and intracranial disease may differ mechanistically, subtype-specific estimates are reported separately and pooling does not imply biological equivalence. Secondary comparisons restricted the cohort to extracranial LVD, ICAD and cardioembolism, including a direct ICAD–extracranial contrast. The registry retained etiologic annotations for most cases; however, a uniform culprit-stenosis threshold, a formal algorithm distinguishing fixed intracranial stenosis from residual embolus, and adjudicator identity or blinding were not consistently available. Fixed residual stenosis and early reocclusion are recognized supportive findings, but are not individually definitive for ICAD [4]. The existing labels were not reclassified from procedural interventions or informal annotations.

Clinical and imaging measures included age, sex, vascular risk factors, prestroke modified Rankin Scale (mRS), National Institutes of Health Stroke Scale (NIHSS), time from last known well, first systolic blood pressure, Alberta Stroke Program Early CT Score (ASPECTS), occlusion site and computed tomography perfusion (CTP) volumes. The registry labeled ischemic core as relative cerebral blood flow <30% and hypoperfusion as time to maximum of the tissue residue function (Tmax) >6 seconds; stored penumbra volume agreed with hypoperfusion minus core in 493/494 numerical records. The software/version and acquisition-specific processing details were not documented. We additionally examined the core-to-hypoperfusion ratio (100 × core/Tmax >6-second volume), restricted to positive denominator values and plausible ratios from 0% to 100%. The hypoperfusion intensity ratio (HIR; Tmax >10-second volume divided by Tmax >6-second volume) [13] could not be calculated because Tmax >10-second volume was not recorded. EVT selection during enrollment was made in the context of evolving criteria [12].

Procedural measures included recorded groin-to-recanalization duration, positive recorded retrieval-pass counts (excluding interval recanalization), carotid-stenting and aborted-EVT flags, and final modified Thrombolysis in Cerebral Infarction (mTICI) grade. Blank intervention flags indicate no documented intervention, not validated nonuse. Success was defined as mTICI 2b–3; one initially unspecified grade 2 was confirmed as 2b on adjudication. Successful-reperfusion sensitivity analyses excluded documented interval recanalization; absence of this flag does not establish device deployment. The recorded duration endpoint in failed cases was not independently verified. Tandem occlusion was examined descriptively using the source working-file flag, with missing values retained; it was not independently adjudicated.

NIHSS was assessed at presentation, 24 hours, 72 hours and discharge; missing values and post-presentation scores of 42 were excluded from examination-based analyses. Discharge NIHSS of 42 was a registry death code, not an examination. In-hospital death was defined by recorded death disposition or discharge NIHSS of 42, with one chart-adjudicated hospice exception. Discharge NIHSS was restricted to survivors with valid examinations. Exact examination timestamps and reasons for missing scores were unavailable; early discharge may contribute to missing later scores. Early neurological improvement (ENI) and deterioration (END) were defined by a decrease or increase of ≥4 points at 24 hours. Home discharge, in-hospital death and 90-day mRS were evaluated. Registry 90-day mRS was corrected to 6 for chart-adjudicated deaths and for patients classified as having died in hospital, including four with previously missing mRS. These were logical outcome corrections, not statistical imputations. Sensitivity analyses retained the original hospice disposition in four unverified cases and left the four originally missing death outcomes unavailable. Baseline-adjusted NIHSS estimates compare examination scores conditional on presenting NIHSS (and prestroke mRS at discharge); they are not within-patient changes or worst NIHSS during hospitalization. ENI and END use paired presentation/24-hour examinations.

The previously described automated pipeline identifies arterial voxels using a convolutional neural network/U-Net-based segmentation approach, reconstructs the three-dimensional arterial mask, and extracts centerlines and branches [5–8]. Five whole-tree geometric measures capture total centerline length, number of extracted arterial branches, mean vessel caliber, vessel curvature/tortuosity and multiscale spatial complexity (box-counting fractal dimension). The sixth measure, qCI, is a hemispheric vascular-filling comparison following spatial registration [5]; the recorded ordinal score (0–3) was treated numerically. All six measures were standardized using the mean and standard deviation (SD) of the pooled available sample. These measures describe the contrast-opacified arterial network, not direct tissue perfusion, microvascular flow or regional hemodynamic reserve. Scanner-specific acquisition timing, reconstruction settings, case-level segmentation quality control and pretreatment angiographic collateral grades were not available in the analytic extract.

### Statistical analysis

Continuous variables are summarized as median [interquartile range (IQR)] and categorical variables as n/N (%), using available cases. Unadjusted two-group comparisons used Mann–Whitney U or Fisher exact tests; three-group comparisons used Kruskal–Wallis or Pearson chi-square tests, with Fisher–Freeman–Halton exact tests for sparse binary contingency tables. Ordinary least squares, logistic and Poisson regression used HC3 heteroskedasticity-robust covariance (affecting standard errors, not the assumed mean model). Models adjusted for age, sex and grouped occlusion site (ICA, M1, distal anterior and posterior circulation); post-presentation NIHSS, ENI/END, home discharge, mortality and 90-day outcomes additionally adjusted for presenting NIHSS, and discharge NIHSS, home discharge, mortality and 90-day outcomes additionally adjusted for prestroke mRS. These covariates account for demographic and anatomical differences and, where specified, initial severity and prestroke disability; residual confounding remains possible. All regression models used outcome-specific complete cases. Models compared pooled LVD with non-LVD and extracranial LVD and ICAD with cardioembolism; direct subtype contrasts were exploratory. No prespecified clinical endpoint hierarchy was documented. Benjamini–Hochberg FDR correction was applied separately to six pooled and twelve subtype CTA contrasts. A post hoc sensitivity analysis applied FDR correction separately to all 15 adjusted clinical/procedural pooled contrasts and 30 subtype contrasts in Tables 2 and 4; nominal P values and confidence intervals remain exploratory. Additional sensitivity analyses added hypertension, diabetes and dyslipidemia to CTA models and a quadratic presenting NIHSS term to follow-up NIHSS models. Other analyses examined presentation time, laterality, blood pressure, year, stent documentation, successful reperfusion and etiology-by-reperfusion interactions. Reporting followed STROBE [14].

For missing 90-day outcomes, observed and missing groups were compared descriptively. A survivor logistic ascertainment model included LVD, age, sex, grouped site, presenting NIHSS, prestroke mRS and categorical discharge destination. Inverse observation probabilities were capped at the observed 99th percentile; classified in-hospital deaths received weight 1. Weighted intervals treat estimated weights as fixed; a sensitivity analysis resampled registry records 500 times, re-estimating the ascertainment model, truncation and weighted outcome model in each replicate to obtain percentile intervals. Binary pattern-mixture sensitivity analysis for mRS 0–2 used 80 imputations per scenario, coefficient uncertainty and log-odds shifts from −2 to +2 only for missing LVD outcomes; missing non-LVD outcomes retained the conditional missing-at-random assumption. The imputation model used the same predictors as ascertainment and was fitted to observed survivors; coefficients were sampled from their estimated multivariate normal distribution, then missing binary outcomes were drawn using shifted predicted probabilities. Functional outcome models omitted discharge destination. Corrected known outcomes were fixed, and log-odds estimates and HC3 variances were combined using Rubin’s rules (Supplementary Table S3). These scenarios test specific departures from missing at random, not all missingness mechanisms.

## Results

The cohort included 102 LVD patients (57 extracranial and 45 ICAD), 403 cardioembolic, 129 cryptogenic/ESUS and 89 other etiologies. Presenting NIHSS was lower with LVD (median 12 vs 16; adjusted difference −4.37, 95% CI −5.83 to −2.91).

Both extracranial LVD (−4.95, −6.76 to −3.15) and ICAD (−4.24, −6.65 to −1.83) showed lower presenting severity than cardioembolism. Pooled cohort characteristics and adjusted associations are shown in Tables 1 and 2; subtype characteristics and adjusted associations are shown in Tables 3 and 4. Occlusion-site distributions differed across etiologic groups; tandem occlusion flags are presented descriptively in Tables 1 and 3.

**Table 1.**
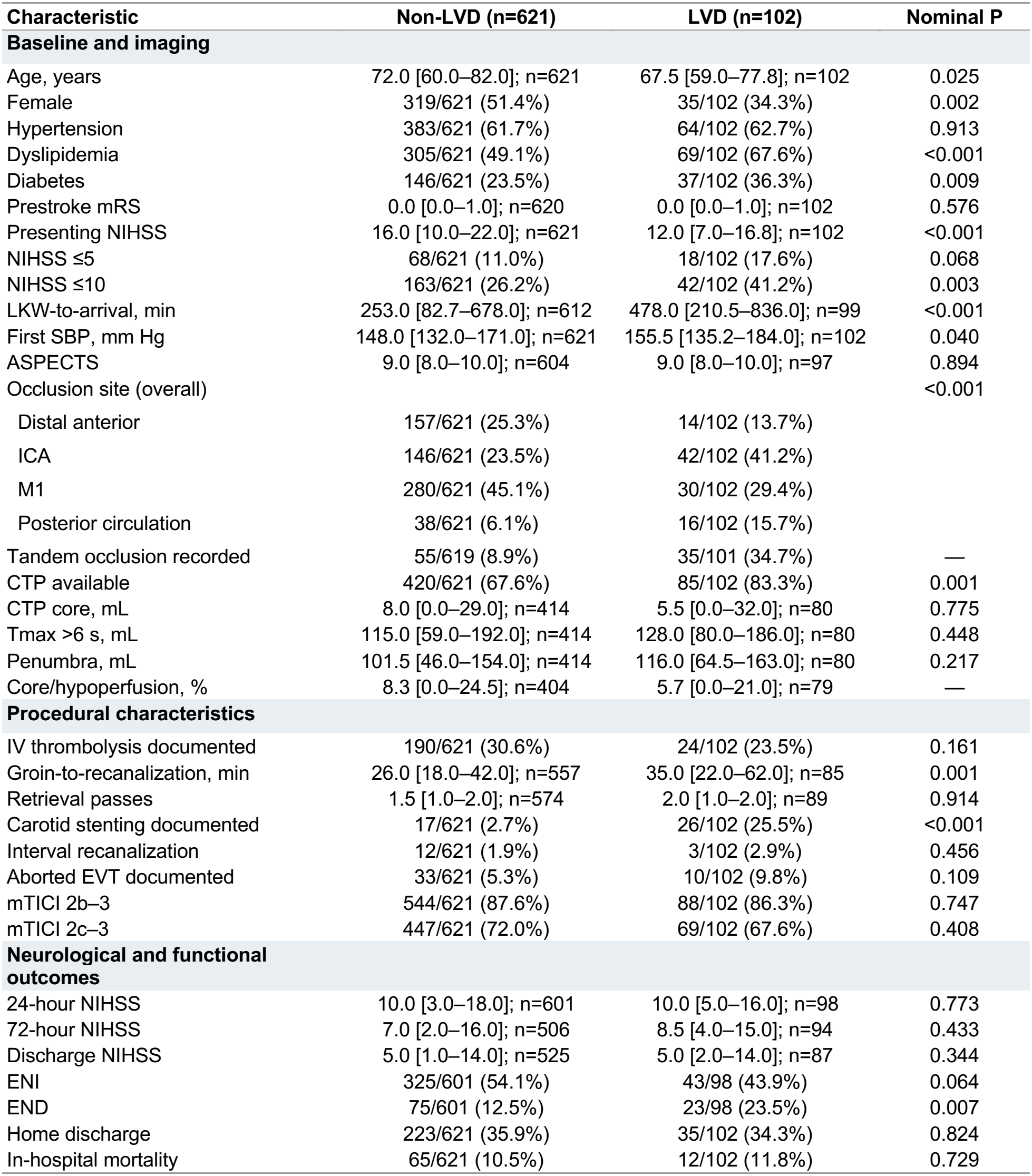
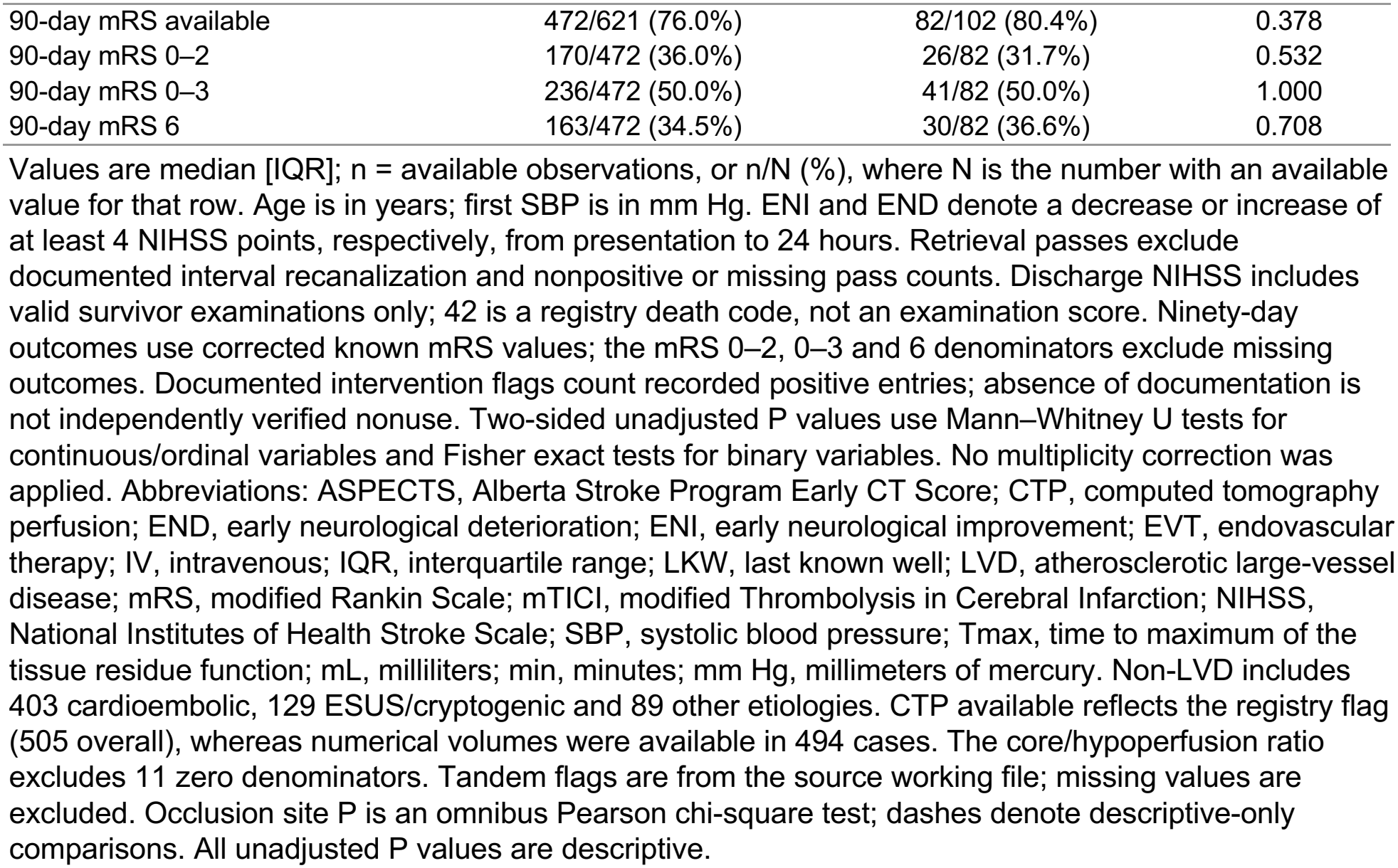
Clinical, imaging, procedural and outcome characteristics by atherosclerotic LVD status.

**Table 2.**
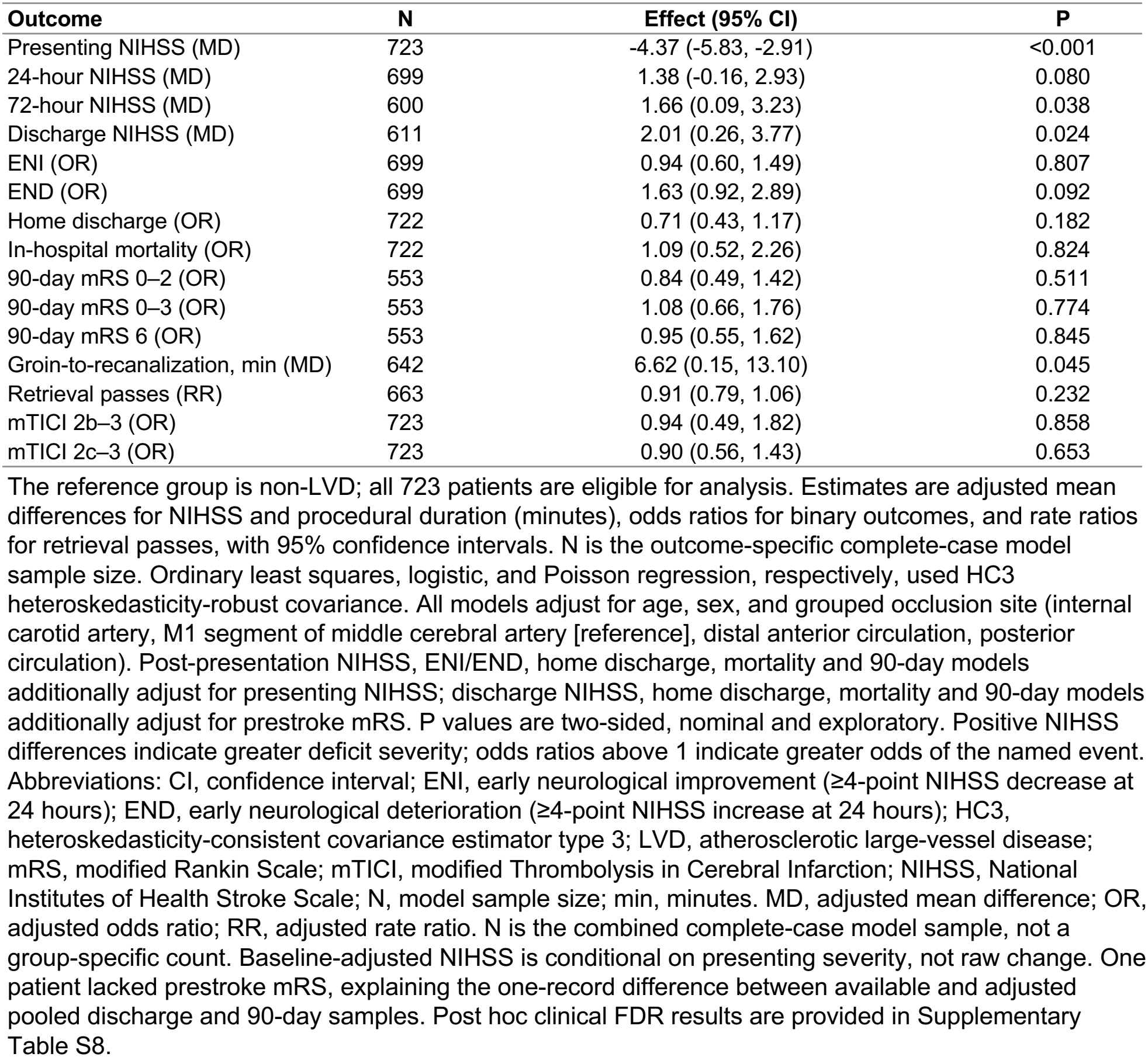
Adjusted associations of atherosclerotic LVD versus non-LVD.

**Table 3.** Clinical, imaging, procedural and outcome characteristics by stroke etiology.

| **Characteristic** | **Extracranial LVD (n=57)** | **ICAD (n=45)** | **CE (n=403)** | **Overall P** |
|---|---|---|---|---|
| **Baseline and imaging** |  |  |  |  |
| Age, years | 64.0 [59.0–75.0]; n=57 | 71.0 [61.0–80.0]; n=45 | 76.0 [66.0–85.0]; n=403 | <0.001 |
| Female | 19/57 (33.3%) | 16/45 (35.6%) | 216/403 (53.6%) | 0.002 |
| Hypertension | 33/57 (57.9%) | 31/45 (68.9%) | 264/403 (65.5%) | 0.447 |
| Dyslipidemia | 35/57 (61.4%) | 34/45 (75.6%) | 211/403 (52.4%) | 0.008 |
| Diabetes | 20/57 (35.1%) | 17/45 (37.8%) | 98/403 (24.3%) | 0.049 |
| Prestroke mRS | 0.0 [0.0–1.0]; n=57 | 0.0 [0.0–1.0]; n=45 | 0.0 [0.0–1.0]; n=403 | 0.911 |
| Presenting NIHSS | 14.0 [8.0–17.0]; n=57 | 11.0 [6.0–15.0]; n=45 | 17.0 [11.0–22.0]; n=403 | <0.001 |
| NIHSS ≤5 | 10/57 (17.5%) | 8/45 (17.8%) | 31/403 (7.7%) | 0.010 |
| NIHSS ≤10 | 21/57 (36.8%) | 21/45 (46.7%) | 93/403 (23.1%) | <0.001 |
| LKW-to-arrival, min | 505.5 [259.0–818.3]; n=56 | 413.0 [161.5–895.5]; n=43 | 214.5 [69.5–637.2]; n=398 | <0.001 |
| First SBP, mm Hg | 149.0 [132.0–184.0]; n=57 | 160.0 [140.0–184.0]; n=45 | 147.0 [131.0–173.0]; n=403 | 0.040 |
| ASPECTS | 9.0 [7.2–10.0]; n=54 | 9.0 [9.0–10.0]; n=43 | 9.0 [8.0–10.0]; n=393 | 0.155 |
| Occlusion site (overall) |  |  |  | <0.001 |
| Distal anterior | 7/57 (12.3%) | 7/45 (15.6%) | 106/403 (26.3%) |  |
| ICA | 33/57 (57.9%) | 9/45 (20.0%) | 86/403 (21.3%) |  |
| M1 | 15/57 (26.3%) | 15/45 (33.3%) | 188/403 (46.7%) |  |
| Posterior circulation | 2/57 (3.5%) | 14/45 (31.1%) | 23/403 (5.7%) |  |
| Tandem occlusion recorded | 30/56 (53.6%) | 5/45 (11.1%) | 33/401 (8.2%) | — |
| CTP available | 50/57 (87.7%) | 35/45 (77.8%) | 268/403 (66.5%) | 0.002 |
| CTP core, mL | 10.0 [4.0–36.0]; n=49 | 2.0 [0.0–11.0]; n=31 | 8.0 [0.0–29.0]; n=268 | 0.052 |
| Tmax >6 s, mL | 150.0 [88.0–195.0]; n=49 | 118.0 [59.0–166.5]; n=31 | 117.0 [67.0–197.2]; n=268 | 0.416 |
| Penumbra, mL | 118.0 [81.0–171.0]; n=49 | 109.0 [52.5–154.5]; n=31 | 103.0 [52.2–158.0]; n=268 | 0.496 |
| Core/hypoperfusion, % | 10.0 [2.5–21.5]; n=48 | 1.1 [0.0–6.1]; n=31 | 8.0 [0.0–24.6]; n=262 | — |
| **Procedural characteristics** |  |  |  |  |
| IV thrombolysis documented | 12/57 (21.1%) | 12/45 (26.7%) | 126/403 (31.3%) | 0.258 |
| Groin-to-recanalization, min | 37.0 [20.3–63.2]; n=50 | 35.0 [23.5–62.0]; n=35 | 25.0 [18.0–39.0]; n=357 | 0.001 |
| Retrieval passes | 2.0 [1.0–2.8]; n=50 | 2.0 [1.0–2.0]; n=39 | 2.0 [1.0–3.0]; n=373 | 0.980 |
| Carotid stenting documented | 22/57 (38.6%) | 4/45 (8.9%) | 3/403 (0.7%) | <0.001 |
| Interval recanalization | 3/57 (5.3%) | 0/45 (0.0%) | 8/403 (2.0%) | 0.179 |
| Aborted EVT documented | 5/57 (8.8%) | 5/45 (11.1%) | 25/403 (6.2%) | 0.313 |
| mTICI 2b–3 | 53/57 (93.0%) | 35/45 (77.8%) | 353/403 (87.6%) | 0.068 |
| mTICI 2c–3 | 41/57 (71.9%) | 28/45 (62.2%) | 293/403 (72.7%) | 0.334 |
| **Neurological and functional outcomes** |  |  |  |  |
| 24-hour NIHSS | 10.0 [4.0–16.0]; n=55 | 10.0 [5.5–16.0]; n=43 | 10.0 [3.0–18.0]; n=392 | 0.880 |
| 72-hour NIHSS | 8.0 [4.0–15.8]; n=54 | 9.5 [3.8–15.0]; n=40 | 8.0 [3.0–16.0]; n=337 | 0.819 |
| Discharge NIHSS | 4.5 [2.0–10.8]; n=50 | 7.0 [2.0–15.0]; n=37 | 5.0 [1.0–14.0]; n=344 | 0.697 |
| ENI | 28/55 (50.9%) | 15/43 (34.9%) | 225/392 (57.4%) | 0.016 |
| END | 11/55 (20.0%) | 12/43 (27.9%) | 48/392 (12.2%) | 0.010 |
| Home discharge | 19/57 (33.3%) | 16/45 (35.6%) | 135/403 (33.5%) | 0.961 |
| In-hospital mortality | 7/57 (12.3%) | 5/45 (11.1%) | 43/403 (10.7%) | 0.898 |
| 90-day mRS available | 46/57 (80.7%) | 36/45 (80.0%) | 311/403 (77.2%) | 0.780 |
| 90-day mRS 0–2 | 17/46 (37.0%) | 9/36 (25.0%) | 113/311 (36.3%) | 0.392 |
| 90-day mRS 0–3 | 25/46 (54.3%) | 16/36 (44.4%) | 159/311 (51.1%) | 0.662 |
| 90-day mRS 6 | 16/46 (34.8%) | 14/36 (38.9%) | 106/311 (34.1%) | 0.848 |

Values are median [IQR]; n = available observations, or n/N (%), where N is the number with an available value for that row. Age is in years; first SBP is in mm Hg. ENI and END denote a decrease or increase of at least 4 NIHSS points, respectively, from presentation to 24 hours. Retrieval passes exclude documented interval recanalization and nonpositive or missing pass counts. Discharge NIHSS includes valid survivor examinations only; 42 is a registry death code, not an examination score. Ninety-day outcomes use corrected known mRS values; the mRS 0–2, 0–3 and 6 denominators exclude missing outcomes. Documented intervention flags count recorded positive entries; absence of documentation is not independently verified nonuse. Overall unadjusted P values use Kruskal–Wallis tests for continuous/ordinal variables and Pearson chi-square tests for binary variables, with Fisher–Freeman–Halton exact tests when an expected cell count is below 5. These are omnibus tests, not pairwise comparisons. No multiplicity correction was applied. Abbreviations: ASPECTS, Alberta Stroke Program Early CT Score; CTP, computed tomography perfusion; END, early neurological deterioration; ENI, early neurological improvement; EVT, endovascular therapy; IV, intravenous; IQR, interquartile range; LKW, last known well; LVD, atherosclerotic large-vessel disease; mRS, modified Rankin Scale; mTICI, modified Thrombolysis in Cerebral Infarction; NIHSS, National Institutes of Health Stroke Scale; SBP, systolic blood pressure; Tmax, time to maximum of the tissue residue function; mL, milliliters; min, minutes; mm Hg, millimeters of mercury. CE, cardioembolism; ICAD, intracranial atherosclerotic disease. CTP available reflects the registry flag; numerical volumes were available in 49/57 extracranial LVD, 31/45 ICAD and 268/403 CE cases (duration in 50/57, 35/45 and 357/403, respectively). Ratio excludes zero denominators. Tandem flags are descriptive and exclude missing values. Occlusion site P is an omnibus Pearson chi-square test; dashes denote descriptive-only comparisons. Unadjusted P values are descriptive, not proof of equivalence or pairwise differences.

**Table 4.** Adjusted associations of extracranial LVD and ICAD versus cardioembolism.

| **Outcome** | **N** | **Extracranial vs CE** | **ICAD vs CE** |
|---|---|---|---|
| Presenting NIHSS (MD) | 505 | -4.95 (-6.76, -3.15); P<0.001 | -4.24 (-6.65, -1.83); P<0.001 |
| 24-hour NIHSS (MD) | 490 | 1.27 (-0.80, 3.34); P=0.228 | 2.40 (0.13, 4.67); P=0.038 |
| 72-hour NIHSS (MD) | 431 | 1.05 (-1.03, 3.13); P=0.323 | 2.63 (0.18, 5.08); P=0.035 |
| Discharge NIHSS (MD) | 431 | 1.22 (-0.94, 3.39); P=0.267 | 3.52 (0.61, 6.43); P=0.018 |
| ENI (OR) | 490 | 1.20 (0.63, 2.27); P=0.576 | 0.57 (0.29, 1.14); P=0.110 |
| END (OR) | 490 | 1.37 (0.61, 3.06); P=0.446 | 2.26 (0.996, 5.11); P=0.051 |
| Home discharge (OR) | 505 | 0.55 (0.28, 1.09); P=0.089 | 0.72 (0.34, 1.53); P=0.391 |
| In-hospital mortality (OR) | 505 | 1.02 (0.39, 2.66); P=0.970 | 0.76 (0.25, 2.26); P=0.616 |
| 90-day mRS 0–2 (OR) | 393 | 0.95 (0.46, 1.98); P=0.900 | 0.56 (0.25, 1.25); P=0.155 |
| 90-day mRS 0–3 (OR) | 393 | 1.00 (0.50, 2.00); P=0.999 | 0.89 (0.43, 1.84); P=0.759 |
| 90-day mRS 6 (OR) | 393 | 1.14 (0.54, 2.39); P=0.736 | 1.00 (0.47, 2.13); P=0.998 |
| Groin-to-recanalization, min (MD) | 442 | 7.71 (-0.47, 15.90); P=0.065 | 12.35 (2.00, 22.70); P=0.019 |
| Retrieval passes (RR) | 462 | 0.87 (0.73, 1.04); P=0.125 | 0.97 (0.76, 1.23); P=0.786 |
| mTICI 2b–3 (OR) | 505 | 1.68 (0.56, 5.09); P=0.355 | 0.50 (0.21, 1.14); P=0.099 |
| mTICI 2c–3 (OR) | 505 | 1.23 (0.63, 2.38); P=0.544 | 0.64 (0.32, 1.28); P=0.206 |

Cardioembolism is the reference; the eligible cohort includes 57 extracranial LVD, 45 ICAD and 403 cardioembolic patients. Estimates are adjusted mean differences for NIHSS and procedural duration (minutes), odds ratios for binary outcomes, and rate ratios for retrieval passes, with 95% confidence intervals. N is the outcome-specific complete-case model sample size. Ordinary least squares, logistic, and Poisson regression, respectively, used HC3 heteroskedasticity-robust covariance. All models adjust for age, sex, and grouped occlusion site (internal carotid artery, M1 segment of middle cerebral artery [reference], distal anterior circulation, posterior circulation). Post-presentation NIHSS, ENI/END, home discharge, mortality and 90-day models additionally adjust for presenting NIHSS; discharge NIHSS, home discharge, mortality and 90-day models additionally adjust for prestroke mRS. P values are two-sided, nominal and exploratory. Positive NIHSS differences indicate greater deficit severity; odds ratios above 1 indicate greater odds of the named event. Abbreviations: CI, confidence interval; ENI, early neurological improvement (≥4-point NIHSS decrease at 24 hours); END, early neurological deterioration (≥4-point NIHSS increase at 24 hours); HC3, heteroskedasticity-consistent covariance estimator type 3; LVD, atherosclerotic large-vessel disease; mRS, modified Rankin Scale; mTICI, modified Thrombolysis in Cerebral Infarction; NIHSS, National Institutes of Health Stroke Scale; N, model sample size; min, minutes. CE, cardioembolism; ICAD, intracranial atherosclerotic disease. MD, adjusted mean difference; OR, adjusted odds ratio; RR, adjusted rate ratio. N is the combined complete-case model sample, not a group-specific count. Baseline-adjusted NIHSS is conditional on presenting severity, not raw change. One patient lacked prestroke mRS, explaining the one-record difference between available and adjusted pooled discharge and 90-day samples. Post hoc clinical FDR results are provided in Supplementary Table S8. Direct ICAD–extracranial contrasts are in Supplementary Table S4.

No pooled or subtype-specific CTA-derived vascular association remained statistically significant after FDR correction (Figure 2). Pooled qCI differed by +0.175 SD (−0.027 to +0.377; q=0.268) and diameter by −0.180 SD (−0.375 to +0.014; q=0.268).

**Figure 2.**
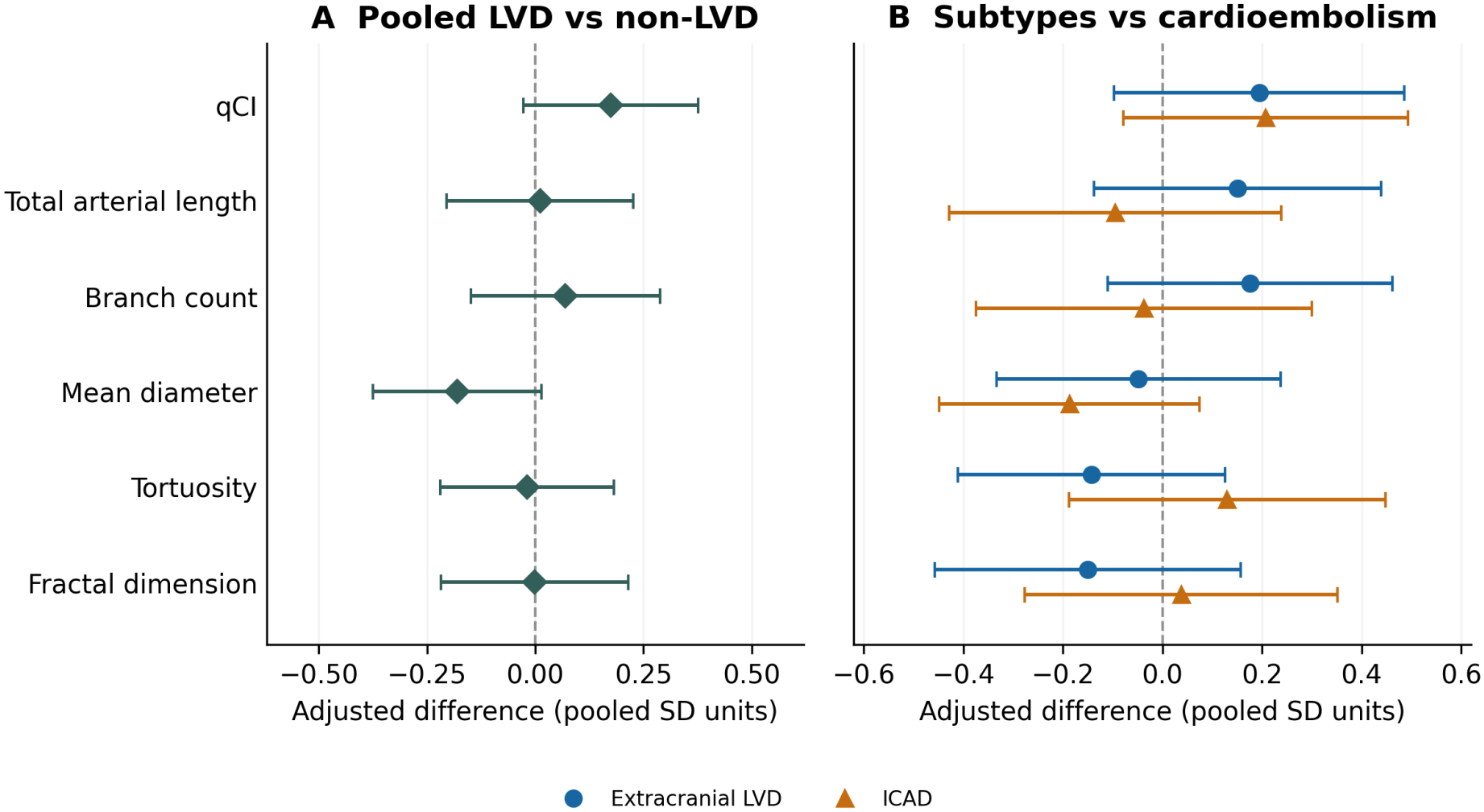
Adjusted CTA-derived vascular contrasts in pooled-sample standard deviation (SD) units. Panel A compares pooled LVD with non-LVD; panel B compares the subtypes with CE. Confidence intervals are nominal 95% intervals; FDR correction applies separately to six pooled and twelve subtype tests. Supplementary Table S1 reports model N and q values. Estimates near zero do not establish equivalence. Abbreviations: CTA, computed tomography angiography; CE, cardioembolism; FDR, false discovery rate; ICAD, intracranial atherosclerotic disease; LVD, atherosclerotic large-vessel disease; qCI, quantitative collateral index.

Subtype qCI differences were +0.194 SD for extracranial LVD and +0.207 SD for ICAD, relative to cardioembolism. Additional adjustment for hypertension, diabetes and dyslipidemia did not change the FDR conclusion (Supplementary Table S7). Of 505 patients with a CTP availability flag, 494 had numerical volumes. Pooled LVD was not associated with statistically significant differences in core, Tmax >6-second or penumbra volumes. ICAD had a nominally smaller core than cardioembolism (adjusted difference −8.40 mL, 95% CI −16.70 to −0.10; P=0.047; Supplementary Table S1). The core-to-hypoperfusion ratio was evaluable in 483 cases (11 with zero hypoperfusion excluded); median ratios were 10.0%, 1.1% and 8.0% for extracranial LVD, ICAD and cardioembolism, respectively. ICAD had a nominally lower adjusted ratio than cardioembolism (−6.82 percentage points, 95% CI −12.72 to −0.92; P=0.023; Supplementary Table S6). These exploratory perfusion comparisons were not multiplicity-corrected. Supplementary Figure S5 shows the CTP volume distributions.

Recorded procedural duration was available in 642 patients. LVD was associated with +6.62 minutes (0.15–13.10); ICAD was associated with +12.35 minutes (2.00– 22.70), whereas the extracranial estimate was +7.71 (−0.47–15.90). ICAD pass-count rate ratio was 0.97 (0.76–1.23). Carotid-stenting flags were documented in 22/57 extracranial LVD, 4/45 ICAD and 3/403 cardioembolic patients. These flags do not establish intracranial rescue therapy. Classified successful reperfusion occurred in 88/102 LVD and 544/621 non-LVD patients. Of 15 interval-recanalization cases, 13 had final mTICI 2b–3 and two had mTICI 0–2a. In the successful-reperfusion subgroup excluding those 13 cases (n=619 overall; n=432 in the three-etiology comparison), ICAD remained associated with +11.72 minutes (1.19–22.25). The complete final mTICI distribution is shown in Supplementary Figure S4.

Eligible 24-hour, 72-hour and survivor discharge NIHSS were available in 699, 600 and 612 records, respectively. Pooled baseline-adjusted differences were +1.38 (−0.16 to 2.93), +1.66 (0.09 to 3.23) and +2.01 (0.26 to 3.77). Although 24-hour NIHSS medians were 10 in all three etiologies (Table 3), ICAD was associated with higher follow-up NIHSS conditional on presenting severity at 24 hours (+2.40, 0.13 to 4.67), 72 hours (+2.63, 0.18 to 5.08) and discharge (+3.52, 0.61 to 6.43). Adding a quadratic term for presenting NIHSS yielded similar estimates (Supplementary Table S6). Among successfully reperfused cases excluding interval recanalization, these point estimates were smaller (+1.43, +1.60 and +1.81, respectively), with confidence intervals including zero. The adjusted discharge NIHSS model included 611 complete cases because one patient lacked prestroke mRS. Pooled ENI and END associations were not statistically significant after baseline adjustment. Only presenting NIHSS associations remained statistically significant after post hoc FDR correction of clinical/procedural contrasts (Supplementary Table S8). Figure 3 shows unadjusted available-case examinations, not longitudinal trajectories. Supplementary Figure S6 presents unadjusted ENI and END rates.

**Figure 3.**
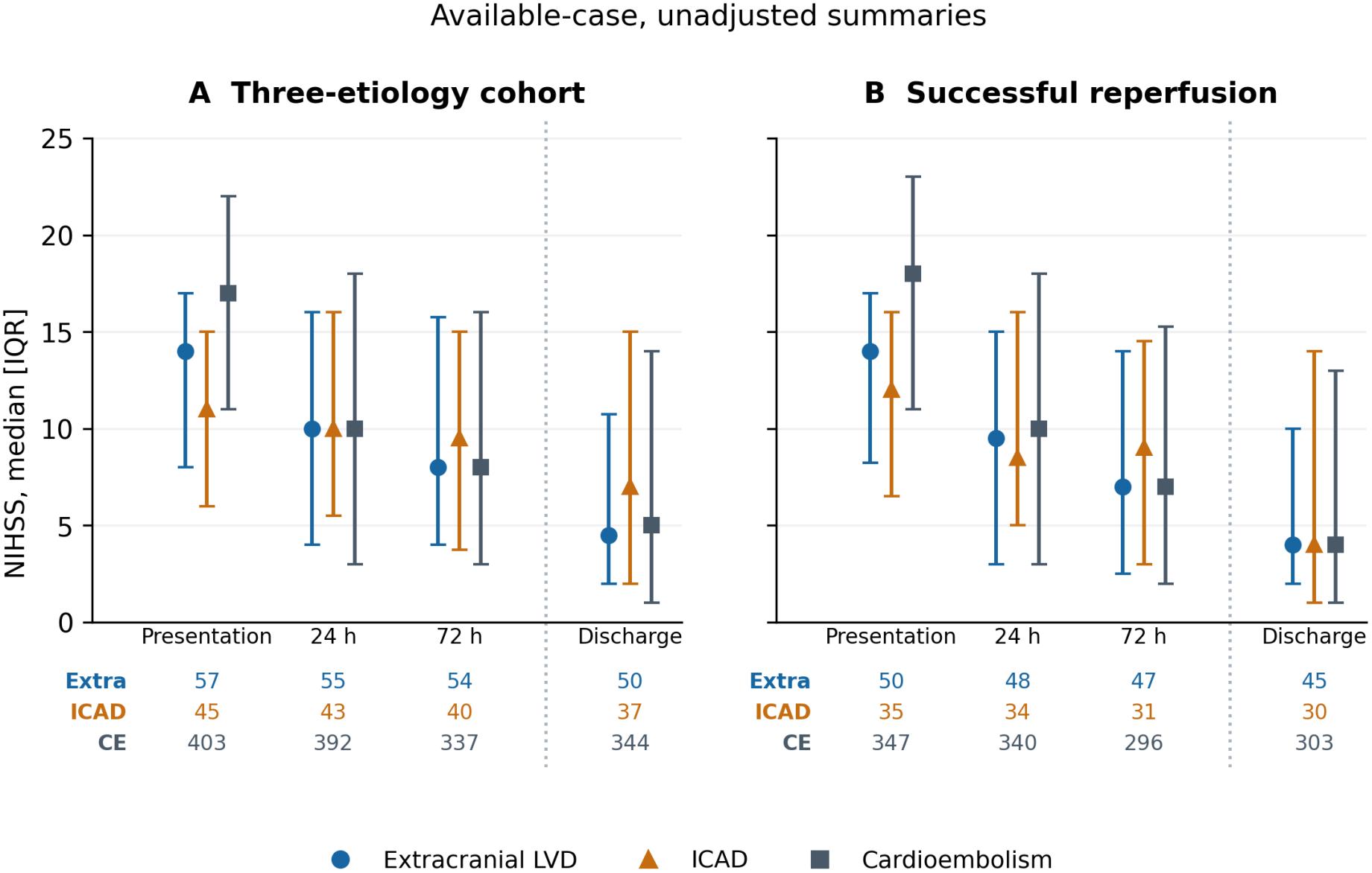
Available-case unadjusted NIHSS medians and interquartile ranges (IQRs; bars are not confidence intervals), with group-specific examination counts. The unconnected points summarize different available-case samples, not a fixed longitudinal cohort or adjusted model estimates. Discharge is not a fixed elapsed time and includes survivors only. Panel A is the three-etiology cohort; panel B restricts to successful reperfusion (mTICI 2b–3), excluding documented interval recanalization. Similar observed 24-hour medians are compatible with higher baseline-adjusted NIHSS in ICAD. Abbreviations: CE, cardioembolism; ICAD, intracranial atherosclerotic disease; LVD, atherosclerotic large-vessel disease; NIHSS, National Institutes of Health Stroke Scale; mTICI, modified Thrombolysis in Cerebral Infarction.

Ninety-day mRS was known in 554/723 patients (76.6%), including 82/102 LVD and 472/621 non-LVD patients. Functional independence was observed in 26/82 (31.7%) versus 170/472 (36.0%). Among 553 complete cases (one missing prestroke mRS), the adjusted OR was 0.84 (0.49–1.42); the inverse-probability weighted OR was 0.83 (0.52–1.33); the full-procedure bootstrap percentile interval was 0.45–1.42. Ascertainment probability and weight diagnostics are reported in Supplementary Table S9. In-hospital mortality occurred in 12/102 (11.8%) and 65/621 (10.5%), respectively (adjusted OR 1.09, 0.52–2.26). In the successful-reperfusion ICAD subgroup, the adjusted OR for functional independence versus cardioembolism was 0.44 (0.18–1.07), farther from unity than in the full three-etiology analysis (0.56 [0.25–1.25]). Pattern-mixture estimates varied from 0.61 to 1.14 depending on the specified shifts in missing LVD outcomes; all intervals included unity (Supplementary Figure S1). The mortality association was similar using recorded death disposition with the chart-adjudicated hospice exception (Supplementary Table S4). Corrected known mRS distributions by etiology and reperfusion are shown in Supplementary Figures S2 and S3; follow-up ascertainment by discharge disposition is shown in Supplementary Figure S1. Figure 4 summarizes the adjusted etiology-specific contrasts before and after restriction to successful reperfusion (Supplementary Table S5).

**Figure 4.**
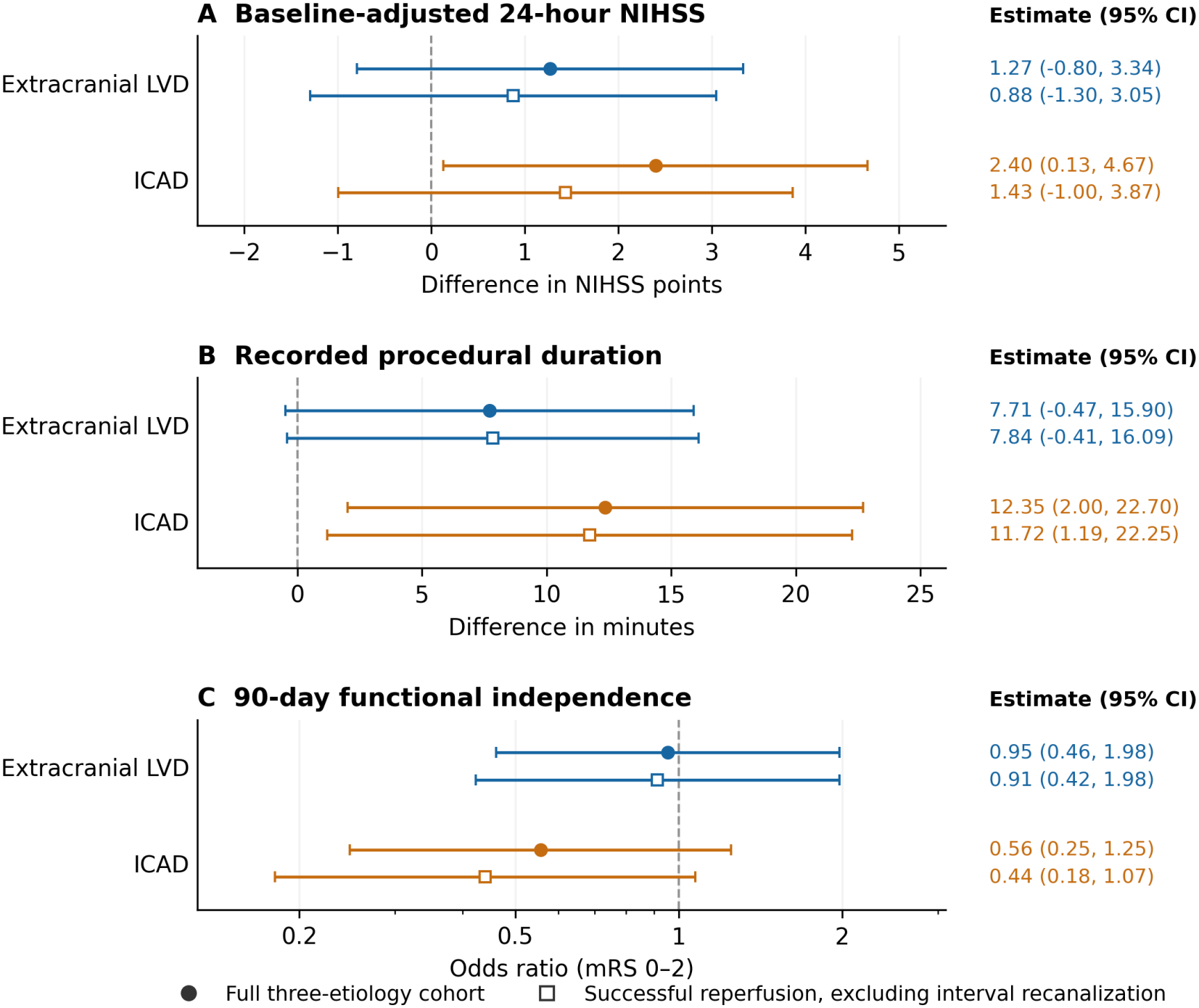
Adjusted 24-hour NIHSS, recorded procedural duration and 90-day functional independence contrasts relative to cardioembolism. Filled circles represent the full three-etiology cohort and open squares represent successful reperfusion excluding documented interval recanalization; these analyses overlap. 24-hour NIHSS illustrates the earliest scheduled follow-up; 72-hour and discharge estimates are reported in Table 4 and Supplementary Table S5, which also provide outcome-specific model N. Nominal 95% confidence intervals are shown. Models adjust for age, sex and grouped occlusion site; 24-hour NIHSS additionally adjusts for presenting NIHSS and mRS 0–2 additionally adjusts for presenting NIHSS and prestroke mRS. Positive mean differences indicate higher NIHSS or longer duration; OR below 1 indicates lower odds of independence. Smaller estimates in the selected subgroup do not establish interaction. Abbreviations: CE, cardioembolism; CI, confidence interval; ICAD, intracranial atherosclerotic disease; LVD, atherosclerotic large-vessel disease; NIHSS, National Institutes of Health Stroke Scale; mRS, modified Rankin Scale; OR, odds ratio.

## Discussion

In this EVT-intended cohort, atherosclerotic etiologies were associated with lower presenting NIHSS, without a demonstrated 90-day functional advantage. Quantitative CTA-derived vascular measures provided no statistically supported etiology-specific differences after FDR correction, including after vascular-risk adjustment. ICAD showed exploratory associations with longer recorded procedural duration and higher follow-up NIHSS conditional on baseline severity. Our findings extend prior clinical and perfusion comparisons [1] by jointly evaluating quantitative vascular, perfusion, procedural and follow-up neurological phenotypes. Only presenting severity associations remained statistically significant in the post hoc clinical FDR sensitivity analysis.

Chronic arterial narrowing could facilitate collateral recruitment before the index occlusion, consistent with lower presenting NIHSS reported in an earlier ICAD study [1]. However, the present data do not demonstrate that chronic atherosclerosis is protective. The nominally lower core-to-hypoperfusion ratio in ICAD may be consistent with slower tissue injury relative to hypoperfused tissue, but this cross-sectional ratio is not a measure of infarct growth or collateral reserve. Global CTA differences in qCI and diameter were small and uncertain; absence of statistical significance does not establish equivalent vascular anatomy. Early contrast acquisition may underestimate delayed pial collateral filling [11]; spatial resolution and whole-tree averaging may obscure regional or microvascular adaptation. Future work using territory-specific measures, dynamic perfusion and appropriately acquired pretreatment angiographic collateral grading could distinguish structural remodeling from functional collateral recruitment [5–8,10]. Routine procedural DSA may not include the necessary injections and delayed phases. The present study lacks validated DSA collateral data and HIR.

Selection for EVT is another plausible explanation for part of the initial NIHSS difference. Patients with chronic stenosis, fluctuating symptoms or residual flow may have been selected for angiography at different clinical thresholds from patients with embolic occlusion. LVD patients presented later and underwent CTP more frequently. Adjustment for time, year and measured clinical factors did not remove the NIHSS association, but cannot eliminate selection bias. The findings do not describe all acute large-vessel occlusions or establish which patients would benefit from EVT versus medical management.

The dissociation between milder presenting deficits and higher follow-up NIHSS conditional on baseline severity was most apparent in ICAD. Similar unadjusted 24-hour medians across etiologies are compatible with positive baseline-adjusted coefficients; neither unadjusted summaries nor conditional models quantify individual recovery trajectories. Attenuation of NIHSS point estimates following restriction to successful reperfusion generates a hypothesis about reperfusion quality, but conditioning on a post-treatment variable can introduce selection bias. Neither these overlapping subgroup comparisons nor different significance labels establish effect modification or causal mediation. Formal NIHSS interaction estimates were imprecise; a sparse cell caused separation in the extracranial-by-reperfusion functional outcome model, precluding reliable inference for that interaction. The ICAD functional-independence estimate moved farther from unity after restriction, unlike the NIHSS estimates.

ICAD was associated with longer procedural duration despite no clear increase in retrieval passes. Fixed residual stenosis, recurrent occlusion and additional angiographic or rescue treatment may account for this finding [2–4,15]. Carotid-stenting flags were more frequent in extracranial disease; the database does not distinguish intracranial rescue angioplasty, stenting or rescue antiplatelet strategies. These potential mechanisms were not measured and require dedicated chart review. The ANGEL-REBOOT randomized trial did not establish a functional benefit of routine bailout angioplasty or stenting in its selected population [15]. Quantitative reperfusion assessment and post-thrombectomy vascular morphology may provide additional insight [16,17]. Adjustment for presenting NIHSS and the carotid-stent flag yielded an ICAD duration difference of +10.42 minutes (0.12–20.72); this is descriptive conditioning on a post-exposure variable, not mediation.

Threshold-based recovery measures depend on initial severity. Post-EVT neurological deterioration and other complications were evaluated in a related morphology-based prediction study [18]. Although 90-day outcomes showed no demonstrated benefit with LVD, missing follow-up and wide confidence intervals preclude claims of equivalence. Missing later NIHSS may reflect earlier discharge as well as unavailable examinations; survivor-only discharge NIHSS is subject to selection. A longitudinal analysis would require explicit handling of death, informative discharge and missing assessments.

## Strengths and limitations

Strengths include a well-characterized EVT-intended registry extract, etiology-specific comparisons, quantitative CTA and CTP measures, procedural data and sensitivity analyses. The chief limitations are exposure misclassification (nonuniformly documented etiologic criteria, adjudication and rescue-intervention details), selection into EVT at a single center and lack of case-level CTA quality control, acquisition timing, validated angiographic collateral grades and HIR. CTP processing details and tandem status were not independently verified. Serial examinations and 90-day outcomes were incompletely observed, with potentially informative missingness despite sensitivity analyses and uncertainty in four hospice records classified as in-hospital deaths by the discharge NIHSS death-code convention. The ICAD subgroup included only 45 patients; sparse interactions, imprecise estimates, numerous comparisons and residual confounding require exploratory interpretation. This observational analysis cannot identify causal effects of EVT, reperfusion or rescue treatment.

## Conclusions

Atherosclerotic stroke was associated with milder presentation but no demonstrated long-term functional advantage. CTA-derived vascular measures did not show a statistically supported etiology-specific pattern after FDR correction. The exploratory associations of ICAD with longer procedural duration and higher follow-up NIHSS conditional on presenting severity require confirmation. Further work should evaluate regional collateral physiology and lesion-specific procedural strategies.

## Data Availability

The source registry has been used in related analyses under Inova protocol INOVA-2024-103 and University of California, Riverside protocol 30175. Patient-level data are not publicly available because of institutional and privacy restrictions.

## Acknowledgments

Sources of funding

This work used resources supported by NIH/NINDS R01NS131554 to KL and PTF and Inova Seed grants to JW and PTF.

## AI use

ChatGPT (OpenAI) was used for editorial revision, reference verification, additional sensitivity analyses and replotting figures from aggregate and model estimates. The authors are responsible for verification and interpretation of all analyses and manuscript content.

